# The Overlooked Weaknesses of Digital Transformation in Brazilian Primary Health Care: Evidence from Municipal Health Managers

**DOI:** 10.64898/2026.12.22.26371110

**Authors:** Virgínia Fava, Luís Velez Lapão

## Abstract

This study analyzes municipal health managers’ perceptions of the adoption of digital technologies in Primary Healthcare in Brazil, considering these actors’ responsibility in the digitalization of healthcare services within the decentralized context of the Unified Health System. It employed a cross-sectional, descriptive study design with a quantitative approach, conducted between November 18 and December 20, 2024, using an online questionnaire sent to all 5,570 municipal health secretaries. A total of 670 responses were obtained from all regions of the country, of which 485 were included in the analysis. The instrument addressed the digital technologies currently used in Primary Healthcare, technologies considered useful for improving care, barriers to implementation, and respondents’ characteristics. The results show that the most widely used technologies support health professionals’ work, while tools that support patients are less prevalent. Respondents highlighted the potential of teleconsultation (42.8%) and the development of patient portals (59.1%) to improve care quality. Significant concerns remain about the shortage of qualified professionals and the limited availability of teleconsultation services. The conclusion points out that regional inequalities and structural limitations persist, constraining the digital transformation of Primary Healthcare.

## Introduction

Digital health services is a growing field that combines medical informatics, healthcare monitoring and new business models, encompassing the provision of healthcare services and information through internet-connected technologies that enable interaction with and monitoring of patients anywhere and at any time. The aim of digital health is to harness new information and communication technologies (e.g., digital platforms, sensors, data analytics and AI) to improve access to healthcare at local, regional and global levels (Eysenbach, 2001; Rosenlund; Kinnunen; Saranto, 2023).

Although numerous health information systems and digital health applications have been developed and made available since the 2000s, it was primarily the COVID-19 pandemic in 2020 that significantly accelerated the implementation of these digital technologies, particularly in Primary Healthcare (PHC), highlighting their importance in healthcare delivery and maintaining close contact with patients (Lapão et al., 2021; Pagliari, 2021). Nevertheless, the digital transformation of healthcare continues to lag other industries, such as telecommunications and tourism (Meskó, 2022; Pfitzer *et al*., 2024).

Several studies have demonstrated the contributions of digital technologies to improving healthcare. Digital health interventions have been effective in improving individuals’ health behaviours, clinical assessment, treatment adherence and care coordination (Ibrahim et al., 2022). Positive impacts of digital health interventions have been observed in improving HbA1c levels among patients diagnosed with type 1 or type 2 diabetes mellitus and those with prediabetes (Stevens et al., 2022); increasing medication adherence and physical activity, reducing cardiovascular risks and improving arrhythmia detection in cardiovascular disease management (Santo; Redfern, 2020); promoting overall engagement in health behaviours, such as physical activity, dietary behaviours, medication adherence and sun protection practices (Thomas Craig et al., 2021); improving quality of life, psychological outcomes and screening behaviours among cancer patients (Shaffer et al., 2023); and improving mental health (Gan et al., 2021). However, these tools have not been widely adopted to deliver healthcare services at scale, thereby limiting the translation of research evidence into health practice.

In the context of PHC, there appears to be a consensus regarding the factors that facilitate and hinder the implementation of digital technologies in healthcare facilities. However, evidence regarding their impact on the quality of healthcare services and patients’ clinical outcomes remains inconsistent. This highlights the need to examine the entire impact pathway and the causal relationships between implementation, the development of new business models, healthcare service quality, the need for new management competencies and clinical outcomes, to support the expansion of digital health in PHC (Fava; Lapão, 2024; Maia et al., 2024).

In Brazil, within the framework of the Unified Health System (Sistema Único de Saúde – SUS), efforts to record and organise health information at the national level were established under the Organic Health Law of 1990. These efforts have evolved over time through the creation of the SUS Department of Informatics and the implementation of widely distributed health information systems, such as the Live Birth Information System (SINASC) and the Notifiable Diseases Information System (SINAN), as well as data analysis systems, including TABWin and TABNet. From the 2000s onwards, the establishment and subsequent revision of the National Policy on Health Information and Informatics in 2004 and 2015, respectively, the launch of the e-SUS initiative in 2012 to provide digital tools for clinical records, and the approval of the e-Health Strategy for Brazil in 2017 laid the foundations for the publication of the Digital Health Strategy for Brazil 2020–2028 (Rachid et al., 2023).

Given Brazil’s federal system, the expansion of health information systems and digital tools under the e-SUS strategy across Brazilian municipalities resulted from coordinated efforts between the Ministry of Health and local health managers, through the National Council of Health Secretaries (Conass) and the National Council of Municipal Health Secretariats (Conasems). However, the impact of these initiatives on improving public healthcare services has yet to be demonstrated.

The COVID-19 pandemic not only highlighted the need for digital technologies to improve access to healthcare but also accelerated the development and implementation of several digital tools promoted by the Ministry of Health. These included Conect SUS, a platform designed to store and make individual health data available to citizens and healthcare professionals, with data recorded and shared through the National Health Data Network (RNDS), as well as various remote communication channels for providing preliminary clinical assessments and guidance to the population through mobile applications, the “Disque Saúde 136” helpline and WhatsApp (Donida; Da Costa; Scherer, 2021). Federal Government initiatives were complemented by actions implemented at regional and local levels, such as teleconsultations between healthcare professionals and with patients, communication and guidance channels for the population, and funding programmes for digital health start-ups (Celuppi et al., 2021).

Over the past two decades, the Federal Government has undertaken significant initiatives to computerise health systems and promote the effective adoption of digital technologies in Brazil. However, Brazilian state and municipal governments have the autonomy to implement the tools provided by the Federal Government or adopt their own digital health solutions, particularly in PHC facilities. This autonomy may result in regional disparities in the digital transformation of PHC services delivered within the SUS.

Although basic patient records have been widely digitised in PHC units with internet access, the full integration of clinical information continues to face structural and operational challenges. In 2023, approximately 92% of PHC units maintained electronic patient registration records, and 95% stored vaccination-related information electronically. Despite these advances, significant gaps remain in the digital availability of more complex data: only 37% of PHC units reported having all patient clinical data available in electronic health records, 53% reported having some clinical data in electronic health records while retaining the remainder in paper-based records, and 7% maintained clinical data exclusively in paper-based records (Núcleo de Informação e Coordenação do Ponto BR, 2024). Ensuring that patients’ registration and clinical data are electronically available is essential for effectively advancing the digital transformation of healthcare.

Given the disparities in the implementation of digital technologies in PHC, the overall objective of this study was to investigate the current state of digital health in Brazilian PHC by exploring municipal health managers’ perceptions of the adoption and integration of new digital health technologies into PHC services in Brazil.

## Methodology

### Study design

This was a cross-sectional, descriptive, quantitative study conducted with municipal health managers in Brazil. The study universe comprised all 5,570 Brazilian municipalities, with the respective municipal health secretaries constituting the target population. Municipal health secretaries who received the invitation and consented to participate in the study were considered eligible. Duplicate responses were excluded. Responses containing only the identification of the municipality, without completion of subsequent questions, were used exclusively to characterise the geographical distribution of respondents and were not included in the analytical sample.

The questionnaire was sent to all 5,570 municipal health secretaries. A total of 672 responses were received, of which two were excluded due to duplication. In cases of duplicate responses, the response with the highest level of questionnaire completion was retained. Consequently, 670 responses were obtained. Of these, 45 respondents declined to participate in the study, and 140 only identified the municipality with which they were affiliated, with the latter being considered exclusively for the analysis of geographical distribution. The analytical sample therefore comprised 485 respondents. Among these, 414 (61.8% of the total responses received) completed the questionnaire in full, while 71 (10.6%) partially completed it; partial responses were retained in the analysis.

Considering the study universe of 5,570 municipalities, the overall response rate was 12.0% (670/5,570). Among the messages that were read, the response rate was 24.9% (670/2,690). Responses covered all five major Brazilian regions, all states and the Federal District, with the exception of Amapá. Lower participation was observed among municipalities in the Northeast region and municipalities with populations of up to 20,000 inhabitants.

### Research instrument and data collection

Data were collected through an electronic questionnaire developed based on the classification of digital health interventions proposed by the World Health Organization (World Health Organization, 2019). The questionnaire was made available through the *SurveyMonkey* platform and administered between 18 November and 20 December 2024.

The questionnaire was structured into three thematic sections. The first investigated the digital health technologies used in municipal PHC facilities, encompassing technologies designed to support healthcare professionals, healthcare service users and patients. This section addressed aspects related to the storage of administrative and clinical data, the recording of information during clinical encounters, and the availability of different digital technologies in PHC units. These included systems for recording and accessing clinical data, patient registration and appointment scheduling, electronic prescribing, referrals and reporting of diagnostic test results, training through digital platforms, teleconsultations, remote monitoring and clinical decision support.

The second section investigated managers’ perceptions of the digital technologies considered most useful for improving the quality of care in PHC and the main barriers to their proper implementation. Respondents were presented with a range of technologies designed to support healthcare professionals and patients, including options related to teleconsultations, clinical decision support, remote monitoring, patient portals, communication and messaging. Barriers related to infrastructure, patients, healthcare professionals, information technology support, health information system integration, billing and reimbursement for remote healthcare services, and legal and regulatory aspects were also investigated.

The third section focused on characterising respondents, including their educational attainment, professional background, length of experience in healthcare service management and self-perceived level of knowledge of digital health technologies. For the latter variable, a five-point scale was used, ranging from 1, corresponding to no knowledge, to 5, corresponding to extensive knowledge.

The questionnaire allowed respondents to select predefined response options while also providing the opportunity to submit additional responses through an open-ended field labelled “Other”. Responses voluntarily provided in this field were subsequently considered in the descriptive thematic analysis of the results.

To analyse municipal health managers’ perceptions of the adoption and integration of digital technologies in PHC, operational categories were defined based on the structure of the data collection instrument. These categories were organised as follows: (1) infrastructure and computerisation of healthcare services, considering administrative and clinical data storage methods and the use of information systems; (2) digital technologies used in PHC, encompassing tools designed to support healthcare professionals and patients; (3) implementation support resources, including training, technical support and dedicated teams responsible for improving and developing technologies; (4) perceived usefulness of digital technologies, corresponding to the tools that managers considered most useful for improving the quality of care; and (5) barriers to implementation, including aspects related to infrastructure, patients, healthcare professionals, information technology support, system integration, billing and reimbursement, and legal and regulatory aspects.

### Data analysis

Initially, responses were organised and reviewed, including the identification and exclusion of duplicate responses and the definition of the analytical sample according to the criteria described above. Categorical variables were analysed using absolute and relative frequencies. For questions concerning the availability of digital technologies, technologies considered useful for improving care, and barriers to implementation, the numbers and percentages of respondents selecting each response option were calculated. For the variable concerning the level of knowledge of digital health technologies and services, measured on a five-point scale, response frequencies and the weighted mean were calculated.

Analyses were conducted using only valid responses to each question, as not all participants completed the questionnaire in full. Consequently, the denominators presented in the results vary according to the number of valid responses to each question.

### Ethical considerations

The study was conducted in accordance with the ethical principles established by Resolution No. 510/2016 of the National Health Council, which establishes the standards applicable to research in the Humanities and Social Sciences. The study was submitted to and approved by the Research Ethics Committee under approval No. 7.051.692. The email addresses of the Municipal Health Secretariats were made available by the National Council of Municipal Health Secretariats (Conasems) following the signing of the Institutional Consent Agreement and the Statement of Responsibility by the researchers. Participants were informed about the objectives of the study, the guarantees of anonymity and the confidentiality of the information provided. Free and informed consent was obtained before participants began completing the questionnaire.

## Results

### Geographical distribution of respondents

The 670 valid responses were obtained from municipal health secretariats across the country’s five major regions, encompassing all states and the Federal District, except for Amapá. Among the 670 respondents, 6.7% (45/670) declined to participate in the study, and 20.9% (140/670) only identified the municipality with which they were affiliated and were therefore considered exclusively for the analysis of the geographical distribution of respondents. Among the remaining 485 respondents, 61.8% (414/670) had completed the questionnaire in full and 10.6% (71/670) had partially completed it, all of which were included in the analysis. Table 1 shows that the distribution of total and complete responses across the major regions is similar to the distribution of municipalities.

**Table 1.** Distribution of municipalities and total and complete questionnaire responses by major region.

| **Major regions** | **Nº of municipalities** | **Nº of responses** |  | **% of municipalities** | **% of responses** |  |
|  |  | **Total** | **Complete** |  | **Total** | **Complete** |
|---|---|---|---|---|---|---|
| Central-West | 467 | 66 | 39 | 8.4% | 9.9% | 9.4% |
| Northeast | 1794 | 200 | 110 | 32.2% | 29.9% | 26.6% |
| North | 450 | 61 | 39 | 8.1% | 9.1% | 9.4% |
| Southeast | 1668 | 212 | 140 | 29.9% | 31.6% | 33.8% |
| South | 1191 | 131 | 86 | 21.4% | 19.6% | 20.8% |
| **Total** | **5570** | **670** | **414** | **100.0%** | **100.0%** | **100.0%** |

**Source:** Authors' own elaboration.

Similarly, the distribution of responses by municipality size reflects the national distribution, with relatively lower participation among representatives of municipalities with up to 20,000 inhabitants. The data therefore indicate good representativeness of Brazilian municipalities in terms of geographical coverage and population size. Although the underrepresentation of municipalities in the Northeast region and municipalities with up to 20,000 inhabitants does not compromise the overall validity of the study, it indicates the need for caution when extrapolating certain findings to these less-represented groups.

**Table 2.** Distribution of municipalities and total and complete questionnaire responses by municipality size (number of inhabitants).

| **Number of inhabitants** | **N of municipalities** | **N of responses** |  | **% of municipalities** | **% of responses** |  |
|  |  | **Total** | **Complete** |  | **Total** | **Complete** |
|---|---|---|---|---|---|---|
| < 5 thousand | 1324 | 151 | 82 | 23.8% | 22.5% | 19.8% |
| 5–10 thousand | 1170 | 130 | 80 | 21.0% | 19.4% | 19.3% |
| 10–20 thousand | 1366 | 147 | 80 | 24.5% | 21.9% | 19.3% |
| 20–50 thousand | 1053 | 135 | 94 | 18.9% | 20.1% | 22.7% |
| 50 to 100 thousand | 338 | 47 | 27 | 6.1% | 7.0% | 6.5% |
| 100 to 500 thousand | 278 | 46 | 38 | 5.0% | 6.9% | 9.2% |
| > 500 thousand | 41 | 14 | 13 | 0.7% | 2.1% | 3.1% |
| **Total** | **5570** | **670** | **414** | **100.0%** | **100.0%** | **100.0%** |

**Source:** Authors' own elaboration.

### Respondent characteristics

Most questionnaire respondents reported having postgraduate qualifications (56.5%; 234/414), followed by those with higher education qualifications (32.9%; 136/414) and secondary education qualifications (10.6%; 44/414). Half of the respondents had an educational background in health sciences or biological sciences (50.0%; 207/414), followed by those with backgrounds in administration, accounting or economics (13.5%; 56/414), humanities or social sciences (12.1%; 50/414), and exact sciences or computer science (3.4%; 14/414).

When asked to assess their level of knowledge of digital health technologies on a scale ranging from 1 (no knowledge) to 5 (extensive knowledge), responses were concentrated around scores of 3 (42.8%; 177/414) and 4 (32.6%; 135/414), yielding a weighted mean of 3.5. Respondents also reported their length of experience in healthcare service management: 18.6% (77/414) had up to two years of experience; 44.5% (184/414) had between three and ten years; 26.6% (110/414) had between 11 and 20 years; and 10.4% (43/414) had more than 20 years of experience in this field.

The data reveal a predominant profile of highly educated respondents with substantial experience in healthcare service management and educational backgrounds primarily in health and biological sciences. Furthermore, an intermediate level of self-reported knowledge of digital health technologies was observed. This profile reveals significant limitations that may hinder the adoption and implementation of technological solutions in healthcare, considering both management experience and knowledge of digital tools.

### Digital health technologies currently used in PHC

One of the basic requirements for implementing digital technologies in healthcare facilities is to ensure that all data associated with healthcare processes are stored in integrated information systems in a structured manner. Regarding this criterion, 20.2% (98/485) of respondents reported that all PHC units in their municipality stored administrative data on paper (data related to management, operations and healthcare delivery support, rather than directly to clinical care), 39.6% (192/485) indicated that all PHC units in their municipality stored these data in information systems, and 40.2% (195/485) reported that both forms of administrative data storage coexisted within primary healthcare units.

Regarding clinical data (relating to patients’ medical histories, health conditions, diagnoses, treatments and follow-up), 6.6% (32/485) of respondents reported that all PHC units in their municipality stored these data on paper, 68.7% (333/485) indicated that all PHC units in their municipality stored these data in information systems, and 24.7% (120/485) reported that both forms of clinical data storage coexisted within PHC units. Additionally, 92.8% (450/485) of respondents reported that physicians and other healthcare professionals recorded patients’ clinical information and other clinical procedures in information systems during healthcare encounters, whenever such systems were available.

The data therefore indicate that not all municipalities have achieved the level of computerisation, organisation and standardisation of health information required to implement certain types of digital technologies to support digital health services. A prioritisation of the digitisation of patients’ clinical data can also be observed, probably because these data are directly related to healthcare delivery, the primary activity of PHC units.

The data also reveal regional disparities in the computerisation of PHC units. The highest percentages of municipalities whose managers reported that their PHC units continued to store administrative data on paper were observed in the Northeast (26.4%), Central-West (20.0%) and North (18.8%) regions, whereas these percentages were lower in the Southeast and South regions, at 16.9% and 17.3%, respectively. Similarly, the percentages of respondents who reported that clinical data were stored exclusively on paper in PHC units were higher in the North (12.5%), Central-West (8.9%) and Northeast (7.9%) regions, indicating differences in computerisation needs across PHC services.

When asked about the use of digital technologies available in PHC units designed to support healthcare professionals, the most frequently reported were: (1) clinical data recording and retrieval systems (87.4%; 390/446); and (2) patient registration and healthcare service scheduling systems (78.0%; 348/446). However, tools that depend on the integration of different data sources, greater structuring and standardisation of clinical information and its interpretation according to clinical protocols or care delivery rules, as well as other healthcare devices (e.g., pulse oximeters, glucose meters, *wearables*), were less frequently reported. These included clinical decision support systems (14.1%; 63/446), systems for remotely monitoring patients’ clinical conditions (15.5%; 69/446) and teleconsultation platforms (21.7%; 97/446 and 23.5%; 105/446). Table 3 presents the number and percentage of responses regarding technologies designed to support healthcare professionals.

**Table 3.** Number and percentage of respondents by digital technology supporting healthcare professionals available in municipal primary healthcare units.

| **Technologies supporting healthcare professionals** | **N** | **%** |
|---|---|---|
| Clinical data recording and retrieval system | 390 | 87.4% |
| Patient registration and healthcare service scheduling system | 348 | 78.0% |
| Electronic medication prescribing system | 228 | 51.1% |
| System for referrals and reporting of diagnostic test results | 214 | 48.0% |
| Training through digital platforms | 189 | 42.4% |
| Healthcare professional–patient teleconsultation | 105 | 23.5% |
| Healthcare professional–healthcare professional teleconsultation | 97 | 21.7% |
| Remote monitoring system for patients' clinical conditions | 69 | 15.5% |
| Clinical decision support system | 63 | 14.1% |
| No digital health technology | 13 | 2.9% |

**Source:** Authors' own elaboration.

Regarding regional differences, it is worth highlighting the higher percentages of teleconsultation use between healthcare professionals and patients and between healthcare professionals in the Northeast (46.3% and 30.1%, respectively) and North (31.1% and 24.4%, respectively) regions. In the remaining regions, these percentages were approximately 12% and 18%, respectively. The greater prevalence of these technologies in the North and Northeast regions may be related to their potential to expand the provision of and access to healthcare services in geographical contexts characterised by greater distances and accessibility challenges. Other technologies, such as clinical decision support systems, were more prevalent in the South (19.8%) and Southeast (18.6%) regions, while being absent in more than 90% of the responding municipalities in the remaining regions.

Regarding the use of digital technologies designed to support patients, 50.4% (225/446) of respondents reported that no tools for this purpose were available in the PHC units of their municipalities. The most frequently reported were: (1) systems for submitting feedback, complaints and suggestions (23.1%; 103/446); and (2) general messaging systems (16.8%; 75/446). The South and Southeast regions stood out as having the highest percentages of respondents using digital technologies designed to support patients in their PHC units. Table 4 shows the number and percentage of responses regarding the listed technologies designed to support patients.

**Table 4.** Number and percentage of respondents by digital technology supporting patients available in municipal primary healthcare units.

| **Technologies supporting patients** | **N** | **%** |
|---|---|---|
| No digital health technology | 225 | 50.4% |
| System for submitting feedback, complaints and suggestions | 103 | 23.1% |
| General messaging system | 75 | 16.8% |
| Patient-to-patient communication system | 67 | 15.0% |
| Personalised messaging system | 39 | 8.7% |
| Public health notification system | 35 | 7.8% |
| Patient portal | 31 | 7.0% |

**Source:** Authors' own elaboration.

When asked about the support resources available within municipalities for the use of these digital technologies in PHC units, responses indicated that these resources were primarily intended to support healthcare professionals. Among respondents, 52.7% (235/446) reported having access to training courses, and 52.0% (232/446) reported having technical support, both intended for healthcare professionals. Resources aimed at improving digital technologies were less frequently reported, such as technical teams responsible for collecting suggestions and recommendations to improve these tools (29.1%; 130/446) and technical teams responsible for developing new functionalities or new tools (19.7%; 88/446). Finally, 18.8% (84/446) reported having no support resources for digital technologies in PHC, and only 7.6% (34/446) reported having technical support specifically intended for patients.

These findings are consistent with those presented previously: as the digital technologies used by a higher percentage of respondents were designed to support healthcare professionals, the available support resources were also directed towards these professionals. Additionally, although a gap remains regarding support for the improvement or development of new tools for use in PHC units, the Central-West and Southeast regions stood out for having higher percentages of responding municipalities with technical teams responsible for collecting suggestions to improve existing tools (above 30%) and developing new functionalities (almost 25%).

### Perceptions of new digital health technologies for improving care in PHC

Regarding municipal health managers’ perceptions of the digital technologies that would be most useful for improving the quality of care if implemented in PHC units, there was no consensus among respondents concerning tools designed to support healthcare professionals, with responses distributed across all options. The most frequently selected option was the healthcare professional–patient teleconsultation tool (42.8%; 179/418), with higher percentages among respondents from the Southeast (53.9%) and Central-West (47.5%) regions. Clinical decision support systems were the second most frequently selected option (36.4%; 152/418), particularly among respondents from the North region (48.7%). It is worth noting that managers from the North region also more frequently selected teleconsultations between healthcare professionals and systems for remotely monitoring patients’ clinical conditions (both at 35.9%).

Among the options described under the “Other” category, there was agreement regarding the need to integrate PHC information systems with those of other healthcare sectors, such as health surveillance and regulation, as well as with systems from other levels of care and private healthcare services. This highlight concerns about the lack of technologies that effectively support healthcare coordination and comprehensiveness of care. Table 5 presents the number and percentage of responses to this question.

**Table 5.** Number and percentage of respondents by digital technology supporting healthcare professionals with the potential to improve PHC in the municipality.

| **Technologies supporting healthcare professionals** | **N** | **%** |
|---|---|---|
| Healthcare professional–patient teleconsultation | 179 | 42.8% |
| Clinical decision support system | 152 | 36.4% |
| Training through digital platforms | 138 | 33.0% |
| System for referrals and reporting of diagnostic test results | 134 | 32.1% |
| Patient registration and healthcare service scheduling system | 131 | 31.3% |
| Remote monitoring system for patients' clinical conditions | 114 | 27.3% |
| Healthcare professional–healthcare professional teleconsultation | 105 | 25.1% |
| Clinical data recording and retrieval system | 92 | 22.0% |
| Electronic medication prescribing system | 64 | 15.3% |
| Other | 9 | 2.2% |

**Source:** Authors' own elaboration.

Among the digital technologies designed to support patients that would be useful for improving care in PHC units, responses were more concentrated around two specific types of tools: (1) a digital patient portal (59.1%; 247/418), with functionalities enabling patients to access their electronic health records and diagnostic test results, promote self-care through monitoring their clinical conditions, and access general health information; and (2) a personalised messaging system (55.3%; 231/418). The “personalised messaging system” option was selected by 72.5% of respondents from the Central-West region, indicating greater demand for this type of technology in that region.

Among the options described under the “Other” category, the most frequently mentioned was an application for scheduling appointments and diagnostic tests, including at the specialist care level. Table 6 shows the number and percentage of responses to this question.

**Table 6.**
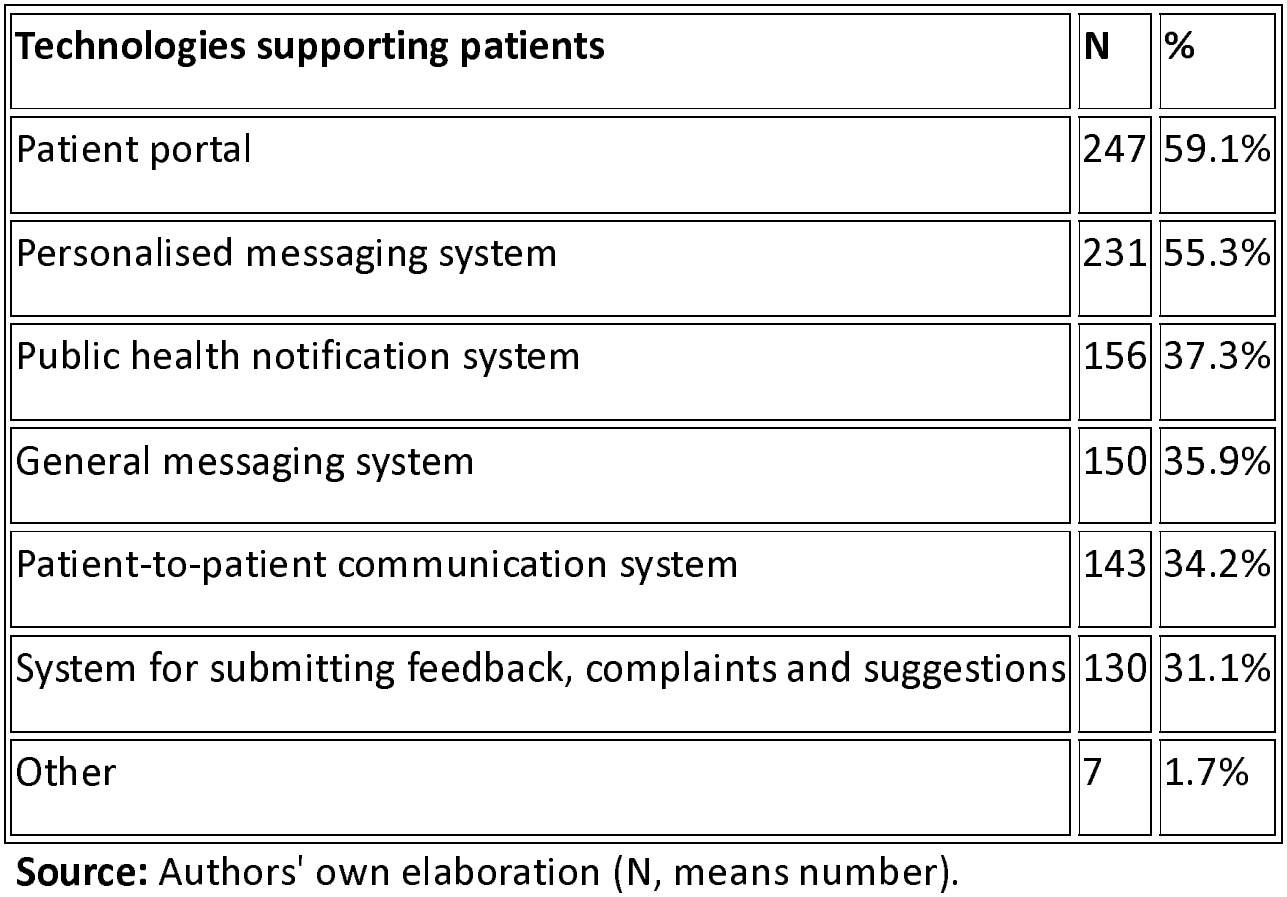
Number and percentage of respondents by digital technology supporting patients with the potential to improve PHC in the municipality.

| **Technologies supporting patients** | **N** | **%** |
|---|---|---|
| Patient portal | 247 | 59.1% |
| Personalised messaging system | 231 | 55.3% |
| Public health notification system | 156 | 37.3% |
| General messaging system | 150 | 35.9% |
| Patient-to-patient communication system | 143 | 34.2% |
| System for submitting feedback, complaints and suggestions | 130 | 31.1% |
| Other | 7 | 1.7% |

**Source:** Authors' own elaboration (N, means number).

When asked about the main barriers to implementing new digital technologies in PHC units, the most frequently reported barrier was the lack of adequate infrastructure (53.1%; 222/418), including the availability of computers and other digital devices, a stable internet connection with good signal quality, and security mechanisms for transmitting confidential information. This finding also highlights that infrastructure challenges need to be addressed at the regional level, as this barrier was selected by more than 60% of respondents from the Central-West, North and Northeast regions, compared with slightly more than 30% of respondents from the South region.

The following barriers were subsequently identified: (1) patient-related barriers (33.7%; 141/418), such as lack of access to the internet and digitally enabled mobile phones, concerns regarding confidentiality and privacy, and the frequent need for support from a supervisor when using technology in a healthcare context; (2) difficulties in contracting adequate information technology support services (32.8%; 137/418); and (3) barriers related to healthcare professionals (32.3%; 135/418), such as reluctance to adopt new approaches to healthcare delivery, concerns regarding patients’ lack of health literacy, and fears of increased workloads. It is worth noting that 51.2% of respondents from the South region identified patient-related barriers as an obstacle to implementing new digital technologies, a higher percentage than in the remaining regions (approximately 30%).

Although spontaneously mentioned in the previous question, the integration of PHC systems with other existing systems and healthcare professionals’ workflows was identified as a barrier by only 29.2% (122/418) of managers, indicating that other barriers may represent more significant obstacles to the adoption of digital technologies. Barriers related to billing and reimbursement for remote healthcare services (12.4%; 52/418) and legal barriers, such as the absence of professional regulation (4.1%; 17/418), were perceived as less important. Among the options described under the “Other” category (4.1%; 17/418), additional barriers were identified, including a lack of digital literacy among patients and healthcare professionals, a lack of protocols for using these technologies in healthcare delivery, and insufficient financial resources.

It is also interesting to note that respondents from the North region more frequently identified barriers related to difficulties in contracting technical support and training services for the use of new tools (43.6%), as well as barriers related to the technologies themselves (23.1%), such as unintuitive interfaces, the provision of excessive or poorly organised information, and recommendations that conflict with established clinical protocols.

## Discussion

The study results reveal substantial participation from municipalities across all Brazilian regions, ensuring satisfactory representativeness in terms of geographical coverage and population size, although participation was lower among municipalities in the Northeast region and those with up to 20,000 inhabitants. The overall response rate was 12.0%, which, despite being modest (but a common percentage in healthcare management studies), enabled a robust analysis, with a predominance of highly educated respondents with some experience in healthcare management and familiarity with digital technologies.

The data analysed indicate significant progress in the adoption of digital technologies in PHC, particularly regarding the recording and retrieval of clinical data by healthcare professionals. However, they also reveal important and concerning limitations, such as the persistent use of exclusively paper-based records in some PHC units and the coexistence of hybrid forms of data storage, particularly for administrative data. This pattern is consistent with national evidence indicating progress in the computerisation of PHC units, but also persistent gaps in the digitisation and integration of clinical and administrative data. Data from the TIC Saúde 2025 survey, for example, already indicated widespread availability of electronic patient registration records, but a lower proportion of units with all clinical data recorded in electronic health records (Cetic.br, 2026).

The prioritisation of clinical over administrative information digitisation reflects an approach centred on direct patient care, which is characteristic of the computerisation process in PHC. Clinical data are directly related to healthcare activities performed in PHC units, whereas administrative processes encompass different management, operational and support activities. The greater degree of digitisation of clinical data may indicate that technology adoption has primarily focused on activities directly associated with patient care, without being accompanied by a transformation of organisational processes. This interpretation is consistent with studies showing that digital transformation in healthcare depends not only on the availability of digital tools but also on their integration into organisational processes and workflows (Fava; Lapão, 2024; Neve *et al*., 2020). Furthermore, this process of integration into organisational processes requires the presence of managers and supervisors, who are rarely available in healthcare units (Bender *et al*., 2024; Nicolás-Agustín; Jiménez-Jiménez; Maeso-Fernandez, 2022).

As a consequence of these gaps, the lack of adequate infrastructure was identified by the majority of respondents as a significant barrier to the implementation of new technologies, with pronounced regional differences. This finding is particularly relevant because it indicates that the digital transformation of PHC is not occurring uniformly across the country. A study conducted in municipalities in Minas Gerais had already identified the importance of management training and technological infrastructure for implementing the systems associated with the e-SUS Primary Care strategy, demonstrating that computerisation depends on the institutional and technical capabilities available at the municipal level (Gontijo *et al*., 2021). Additionally, the OECD’s analysis of the digital transformation of Brazilian PHC highlighted the technical and human resource capabilities of municipalities, particularly smaller ones, as one of the main limitations to the digitisation of healthcare services (OECD, 2021). These disparities therefore limit the expansion of more sophisticated tools, such as clinical decision support systems and remote patient monitoring, whose implementation requires greater standardisation, interoperability and technological infrastructure.

Another issue highlighted by the data is the high level of adherence among healthcare professionals to recording patients’ clinical data and procedures performed in the information systems adopted by PHC units. Healthcare professionals’ attitudes towards digital technologies have been identified as an important factor in the implementation of these new tools (Fava; Lapão, 2024; Nascimento *et al*., 2023). It can therefore be inferred that the initial resistance among healthcare professionals observed during the implementation of new technologies may be effectively reduced through continued exposure to the tools, provided that they genuinely support workflows and improve interactions with patients.

Furthermore, the data reveal that most technologies currently used in PHC units are designed to support healthcare professionals, such as clinical data recording and retrieval systems, patient registration systems, and appointment and diagnostic test scheduling systems. The predominance of these technologies can be interpreted since the provision of digital services depends on the ability to consistently record, organise, store and retrieve information. This would therefore constitute a preliminary stage before the implementation of other technologies, such as teleconsultation platforms and decision support systems, which require well-structured and standardised clinical information. The availability of these tools in municipal PHC units consequently generates greater demand for additional technologies to improve PHC. A clinical decision support system, for example, requires sufficiently structured and standardised data, integration with the systems used by healthcare professionals, and alignment with clinical protocols and care delivery workflows. Recent international evidence reinforces that the implementation of digital technologies in PHC depends on the coordination of interoperable infrastructure, healthcare service organisation, professional training and the integration of technologies into workflows (Edwards *et al*., 2026). Such coordination becomes critical when the implementation of artificial intelligence-based systems in healthcare is envisaged.

Therefore, the digitisation of clinical and administrative records constitutes a necessary but insufficient step towards ensuring the effective use of data in healthcare delivery and management. The use of digital records for clinical and management purposes requires not only their availability but also conditions that ensure the quality, consistency and security of information. Data standardisation and the establishment of protocols and mechanisms that ensure authenticity, integrity, traceability and appropriate identification are particularly relevant when information needs to be shared across different systems and points within the Healthcare Network (Brasil. Ministério da Saúde, 2021; World Health Organization, 2019).

A concerning finding is that only 21.7% and 23.5% of respondents reported having tools for healthcare professional–healthcare professional teleconsultations and healthcare professional–patient telecon-sultations, respectively, in their PHC units, despite the investments made by the Federal Government since 2007, with the establishment of the National Telehealth Programme and its subsequent expansion in 2011, when it was renamed the National Telehealth Brazil Networks Programme. Studies of this programme, which aims to promote integration between PHC professionals and specialists through teleconsultancy, telediagnosis and formative second opinions, have demonstrated the expansion of telehealth centres and the provision of these services, particularly in the Southeast and South regions (Oliveira *et al*., 2017; Taques *et al*., 2023). These studies differ from the findings of the present study, as the percentages of respondents from the North and Northeast regions reporting the availability of digital technologies for these services were higher than those in the Southeast and South regions. This discrepancy may partly result from differences in the units of analysis and study periods, but it may also reflect changes following the COVID-19 pandemic and different territorial needs. Despite the greater availability of teleconsultation tools between healthcare professionals in the North region, there remains demand for this type of technology, which respondents from this region consider important for improving the quality of PHC.

Conversely, tools designed to support and interact with patients still appear to be underutilised in PHC across Brazil. More than half of the respondents reported having no technologies for this purpose. This finding indicates that the digitisation observed in PHC remains predominantly focused on the computerisation of internal healthcare service processes, with limited adoption of digital mechanisms for patient interaction and participation. This gap reinforces managers’ perceptions regarding the need to implement patient portals integrated with PHC units, which could incorporate several functionalities, such as appointment scheduling, access to electronic health records and diagnostic test results, receipt of targeted messages, registration and updating of personal information, and requests for prescription renewals, among others.

Although the Brazilian Federal Government launched a platform for this purpose in August 2020, ConecteSUS Cidadão (Ministério da Saúde, 2001), which subsequently evolved into the “Meu SUS Digital” (MySUS) application, most of its functionalities remain inaccessible to the population. The large number of application downloads from July 2021 onwards was primarily attributable to its functionality for issuing COVID-19 vaccination certificates, which became mandatory for accessing various locations, including government offices, universities and public schools, as well as public and private venues involving large gatherings (major events, cinemas, theatres and gyms), as a measure to contain the spread of the virus. However, between February and December 2022, a declining trend in the number of active users was observed (Ministério da Saúde, 2024a, b). This decline was probably due to the lack of integration of data from PHC units into the National Health Data Network, which is responsible for transmitting information to the “Meu SUS Digital” application. Without this integration, several essential functionalities – such as access to electronic health records, appointment scheduling, access to diagnostic test results and communication with healthcare professionals – remain unavailable, making the application less attractive to users.

The expansion of digital technologies designed for healthcare service users therefore requires more than simply making platforms and devices available. Information presented to citizens must be organised and communicated in language that is understandable and appropriate to their needs, thereby enhancing their ability to access, understand, assess and use information for healthcare purposes. This dimension encompasses both decisions regarding the design and development of technologies and the way in which healthcare professionals and managers record and make information available through digital systems (World Health Organization, 2025). Therefore, a user-centred approach to the digital transformation of PHC requires consideration not only of access to technology but also of the quality, comprehensibility and usefulness of the information provided.

Although training and technical support for healthcare professionals were reported as the most widely available support resources, support for improving digital tools and addressing patients’ needs remains considerably limited. The lack of this type of support was also identified as a barrier to the implementation of new digital technologies by approximately 30% of respondents (specifically, difficulties in contracting specialised services for technical support, requirements analysis and systems development), alongside healthcare professionals’ and patients’ perceptions and attitudes towards the use of these tools. In this context, digital literacy and information literacy competencies are very relevant to healthcare service users, professionals and managers, as they influence their ability to access, understand, assess and use information produced or made available in digital environments. It is therefore necessary to advance the understanding of healthcare professionals’ and patients’ attitudes and ensure that appropriate training in digitisation is provided so that these users can use digital health technologies appropriately and effectively (Neve *et al*., 2020; Pagliari, 2021).

Thus, it is important to advance in a targeted and strategic manner towards the integration of PHC information systems with existing systems used at other levels of healthcare, while ensuring that these information systems are integrated into healthcare professionals’ workflows to prevent increased workloads and promote better access to PHC. The wider implementation of digital technologies therefore requires overcoming several barriers through more integrated public policies, continuous investment and regional strategies to support the digital transformation of PHC.

## Conclusion

The results demonstrate that progress has been made in the adoption of digital technologies in PHC, particularly in the use of systems for recording and retrieving clinical data. However, this progress remains uneven across Brazilian municipalities and regions. The exclusive or combined use of paper-based records and digital systems persists, alongside limitations in infrastructure and technical support, as well as the limited availability of technologies designed specifically for patients.

At the same time, municipal health managers recognise the potential for expanding the use of technologies such as teleconsultations, clinical decision support systems, patient portals and communication tools for healthcare service users. The gap between the current availability of these technologies and their perceived usefulness highlights opportunities for expanding the digital transformation of PHC in Brazil. This is particularly evident in the provision of teleconsultations, where only approximately 25% of respondents reported having the technological resources required to provide teleconsultations, leaving approximately 75% without this capability, which is particularly concerning.

The findings therefore reinforce that the digital transformation of PHC does not depend solely on the availability of new technologies. Adequate infrastructure, technical support, capacity building, system integration, and consideration of the needs of healthcare professionals and service users constitute essential conditions for the successful adoption of these technologies within healthcare services. In this context, the differences observed across regions highlight the need to consider local conditions when defining strategies to support the digital transformation of PHC.

## Data Availability

All data produced in the present work are contained in the manuscript

## Acknowledgements

This research did not receive any specific grant from funding agencies in the public, commercial, or not-for-profit sectors. The authors acknowledge Fundação para a Ciência e a Tecnologia I.P. for its financial support via the project UID/00667: Unidade de Investigação e Desenvolvimento em Engenharia Mecânica e Industrial. The authors also acknowledge the contributions of the discussions with IDeaS Laboratory colleagues at UNIDEMI.

## Ethical Statement

Research Ethics Committee of the National Health Council (Brazil) gave ethical approval for this work (No. 7.051.692).

